# Comparing dimensions of interoception in epilepsy and functional non-epileptic seizures

**DOI:** 10.64898/2026.12.17.26370747

**Authors:** Samia Elkommos, Akihiro Koreki, Rachel Spencer, Celine Fox, Marco Mula, Niruj Agrawal, Sarah Cope, Talia Eilon, Hugo D. Critchley, Mark Edwards, Sarah N. Garfinkel, Mark P. Richardson, Mahinda Yogarajah

## Abstract

**Objectives:** Interoception encompasses the perception, integration and interpretation of internal bodily signals. Alterations in interoception have been demonstrated in people with functional/dissociative seizures (FS), but relatively little is known about interoception in epilepsy. We compared multiple dimensions of interoception in people with epileptic seizures (ES), FS and healthy controls (HC). We hypothesised that people with ES would exhibit alterations in interoception compared with HC, and that metacognitive interoceptive awareness would differ between ES and FS groups.

**Methods:** Thirty-seven participants with FS, 48 with ES and 34 HC completed measures of (1) interoceptive accuracy, assessed using a heartbeat tracking task (HTT) and heartbeat discrimination task (HDT); (2) interoceptive sensibility, assessed using the Body Perception Questionnaire; and (3) metacognitive interoceptive awareness, assessed through the correspondence between trial-by-trial confidence ratings and objective interoceptive task performance.

**Results:** Both ES and FS groups demonstrated significantly elevated interoceptive sensibility and reduced HTT accuracy compared with HC, with no significant differences between the clinical groups on these measures. Whilst HDT accuracy did not differ significantly between groups, metacognitive interoceptive awareness on the HDT was significantly lower in FS than ES (mean 0.50 vs 0.60, p = 0.005), surviving correction for multiple comparisons. The association between HDT awareness and diagnostic group persisted after accounting for anxiety and depression (p = 0.009).

**Conclusions:** People with epilepsy and functional seizures exhibit similarities in subjective bodily experiences and cardiac interoceptive task performance, but differ in their metacognitive appraisal of interoceptive information on the HDT. These findings highlight the importance of distinguishing bodily perception from the ability to evaluate the reliability of that perception. Further investigation of these dimensions may advance our understanding of seizure perception and reporting in epilepsy, and vulnerability to the development of comorbid functional seizures.

**Key Messages:**

- **What is already known on this topic** – *Alterations in interoception have been demonstrated in people with functional seizures and other functional neurological disorders. However, relatively little is known about the different dimensions of interoception, particularly metacognitive interoceptive awareness, in people with epilepsy.*
- **What this study adds** – *People with epilepsy and functional seizures reported experiencing bodily sensations more frequently but performed less accurately on a heartbeat tracking task than healthy controls. Despite no significant difference in heartbeat discrimination accuracy, people with functional seizures demonstrated lower metacognitive interoceptive awareness on this task than those with epilepsy.*
- **How this study might affect research, practice or policy** – *Distinguishing bodily perception from the ability to evaluate the reliability of that perception may provide new insights into seizure disorders. Further investigation of these dimensions of interoception may help us understand inaccurate seizure reporting in epilepsy and vulnerability to the development of comorbid functional seizures.*

## 1. Introduction

Epilepsy is a serious and common neurological disorder, affecting approximately 70 million people worldwide. Neuropsychiatric comorbidities, including mood and anxiety are common,^1, 2^ and somatic symptoms have also been found to be prevalent in epilepsy and associated with a poorer clinical outcomes.^3^ Furthermore, studies comparing subjective seizure reports with objective measures of epileptic seizure occurrence have demonstrated considerable discrepancies, with patients both failing to recognise epileptic seizures and reporting events without an identifiable electrographic correlate.^4^ Functional/dissociative seizures (FS) also occur relatively frequently in people with epilepsy, although the mechanisms underlying this association remain poorly understood.^5^ These observations highlight the potential importance of understanding how people with epilepsy perceive, interpret and evaluate information arising from within their bodies.

Interoception can be defined as the processing, integration, and interpretation of internal bodily signals^6^ and has been implicated in several psychiatric disorders including somatic symptom disorders,^7^ depression and anxiety,^8^ and functional neurological disorders^9, 10^ including FS.^11^ Within a predictive processing framework, interoceptive perception arises through the integration of top-down predictions (priors) concerning the physiological state of the body with incoming bottom-up interoceptive signals.^12^ This process is thought to contribute to bodily self-consciousness or ‘presence’, with disturbances in the integration of these signals potentially contributing to altered bodily experience and disorders of presence.^13^ Despite increasing interest in interoception across neuro-psychiatric disorders, relatively little is known about interoception in people with epilepsy.

Importantly, interoception is not a unitary construct but comprises several distinct and dissociable dimensions.^14, 15^ These include interoceptive accuracy, reflecting objective performance on tasks assessing the perception of internal bodily signals; interoceptive sensibility, reflecting subjective aspects of interoception through self-report; and metacognitive interoceptive awareness, reflecting the extent to which an individual’s confidence in their interoceptive judgements corresponds to their actual performance. Thus, the ability to perceive bodily signals accurately can be distinguished from the ability to evaluate the reliability of those perceptions. This distinction may be particularly relevant to clinical symptom perception, where the experience of bodily sensations, their interpretation and the confidence placed in those interpretations may represent separable processes.

We have previously demonstrated alterations across dimensions of interoception in people with FS, with interoceptive measures associated with dissociative symptoms and seizure frequency. ^11^ Specifically, lower metacognitive interoceptive awareness on the heartbeat discrimination task was associated with greater reported FS frequency. More recent work in individuals with functional motor symptoms and FS has similarly highlighted the potential importance of metacognitive insight, even in the absence of demonstrable impairments in interoceptive accuracy.^16^ These observations raise the possibility that the clinical relevance of altered interoception may depend not only on how accurately individuals perceive bodily signals, but also on their ability to evaluate the reliability of their own perceptions.

There are neuroanatomical reasons to investigate interoception in people with epilepsy. Interoceptive information is conveyed through ascending visceral afferent pathways and processed within a distributed network of brain regions, including the thalamus, insula, anterior cingulate cortex and prefrontal cortex, which contribute to the integration of bodily signals with affective, cognitive and behavioural processes. ^17, 18^ Several of these regions are also implicated in epileptic seizure generation and propagation, and alterations in brain networks in epilepsy may contribute to neuropsychiatric comorbidities independently of ictal activity.^19^ A recent behavioural study demonstrated reduced heartbeat counting performance in people with epilepsy and FS relative to healthy controls, with no significant differences between the clinical groups.^20^ However, whether people with epilepsy and FS exhibit similar alterations across other dimensions of interoception, particularly metacognitive interoceptive awareness, remains unclear. A better understanding of these similarities and differences may provide a basis for investigating the contribution of interoceptive processes to seizure perception and reporting in epilepsy, and potentially to vulnerability to comorbid FS.

The purpose of the present study was to extend our previous work by assessing multiple dimensions of interoception in a cohort of people with epileptic seizures (ES) and compare these with previously studied cohorts of people with FS and healthy controls (HC).^11^ We assessed interoceptive accuracy using behavioural cardiac interoceptive tasks, subjective interoceptive sensibility using self-report measures, and metacognitive interoceptive awareness using the correspondence between trial-by-trial confidence ratings and objective task performance. We hypothesised that people with ES would exhibit alterations in interoceptive measures compared to HC. Furthermore, given our previous observation of an association between interoceptive awareness and FS frequency, we hypothesised that the metacognitive interoceptive awareness would differ between ES and FS groups.

## 2. Materials and Methods

### 2.1 Participants

Patients with a diagnosis of FS or epilepsy were recruited from the outpatient department at Atkinson Morley Regional Neuroscience Unit at St George’s University Hospital, London, between January 2018 and June 2019. FS diagnoses were made by at least two experienced clinicians according to the International League Against Epilepsy (ILAE) criteria, and were documented (n = 21), clinically established (n = 9), or probable (n = 7). Epilepsy diagnoses were made by experienced epileptologists using ILAE practical clinical definitions. Healthy controls were recruited via advertisements at St George’s University / Hospital, age-matched to the epilepsy group, and age and gender-matched to the FS group. Data regarding the FS and control groups have been previously published.^11^

Exclusion criteria for all groups were age < 18 years, learning disability, inability to provide informed consent, language difficulties, concurrent chronic neurological conditions (excluding epilepsy or FS), or medications with direct cardiac effects e.g., beta-blockers. Patients with a dual diagnosis of both epilepsy and FS were excluded.

The study was approved by the Fulham Research Ethics Committee, London, and the Health Research Authority (IRAS 231863, REC 18/LO/0328). All participants provided written informed consent.

### 2.2 Interoceptive Assessments

#### Interoceptive sensibility (self-report)

Trait interoceptive sensibility was measured using the awareness subscale of the Body Perception Questionnaire (BPQ).^21^ This subscale assesses distinct bodily sensations, with participants rating their awareness from “never” to “always” (range: 0 to 4), reflecting the self-reported frequency of bodily sensations.

#### Interoceptive testing procedures

Objective interoceptive accuracy was measured using the heartbeat tracking task (HTT)^22^ and heartbeat discrimination task (HDT)^23^, with a time tracking task (TTT) serving as a control for the HTT. Tasks, equipment, and experimental procedures are detailed further in the Supporting Information. Following each trial, participants rated their confidence using a visual analogue scale (VAS), providing a subjective measure of interoception used to compute metacognitive interoceptive awareness. Following study explanation and informed consent, participants completed questionnaires, followed by interoceptive tasks. The HDT was always administered after the HTT to prevent temporal timing of tones from priming participants toward their heartbeat/ rate. Immediately before testing, participants sat quietly to focus internally on their heartbeat.

1. Heartbeat tracking task (HTT): Participants were instructed: “Without manually checking, can you silently count each heartbeat you feel in your body from the time you hear *start* to when you hear *stop*.” This was repeated six times across randomized trial lengths (25, 30, 35, 40, 45, and 50 seconds).
2. Heartbeat discrimination task (HDT): Participants were instructed: “You will hear ten tones. Please can you tell me if the tones are in or out of sync with your heartbeat.” This was repeated twenty times (ten synchronous, ten asynchronous).
3. Confidence ratings (VAS): On each interoceptive trial, participants rated confidence on a slider scale from the far left (“total guess/ no heartbeat awareness”) to the far right (“complete confidence/ full perception of the heartbeat”).
4. Time tracking task (TTT): Participants were instructed: “You will hear a *start* and *stop* signal. Please estimate the number of seconds that have elapsed between these signals.” This was repeated six times using randomized trial lengths (25, 30, 35, 40, 45, and 50 seconds). The TTT served to act as a control for the HTT to ensure that participants are not simply counting time rather than their heartbeats.

#### Behavioural self-report measures

Depression was assessed with the Beck Depression Inventory (BDI).^24^ Anxiety was assessed using the Beck Anxiety Inventory (BAI).^25^ Dissociative symptoms were assessed using the Somatoform Dissociation Questionnaire (SDQ-20)^26^ and the Multiscale Dissociation Inventory (MDI).^27^

### 2.3 Data Analysis

#### 2.3.1 Interoceptive accuracy and sensibility

Methods for deriving interoceptive accuracy and sensibility have been described previously^14^ and outlined in the Supporting Information.

#### 2.3.2 Interoceptive awareness

Methods for deriving interoceptive awareness and have been described previously^11, 14^ and are detailed in the Supporting Information. Individuals have high interoceptive awareness when they know they performed well when they actually did perform well, or know they performed badly when they actually performed badly on the task.

### 2.4 Statistical Analysis

A one-way independent ANOVA with significance level of *p* < 0.05 was used to assess for differences between the three diagnostic groups for all interoceptive and behavioural measures of: interoceptive accuracy (for the HTT and HDT), interoceptive sensibility (PBQ), interoceptive awareness (for the HTT and HDT), dissociation (MDI, SDQ), depression (BDI), and anxiety (BAI). If the data did not meet assumptions for normality, then a non-parametric alternative (Kruskal Wallis one-way ANOVA) was used instead. Pairwise comparisons were assessed using Tukey’s method post hoc in all cases. False discovery rate (FDR) control using the Benjamini and Hochberg method was used to correct P values and control error rates arising from multiple statistical testing. Correction for multiple comparisons was performed using the Benjamini and Hochberg procedure using the formula (i / m) x q, whereby I = rank of p-value, m = total number of tests and q = false discovery rate (FDR). For FDR analysis, q < 0.05 was chosen.

For any interoceptive measures differing significantly between patient groups (ES and FS) correlation analysis and logistic regression models tested whether groups differences could be explained by confounders such as anxiety or depression. Since HDT awareness differed significantly between groups, further analysis proceeded in two steps: first, correlations between HDT awareness, BAI and BDI were evaluated; second, a logistic regression model examined HDT awareness in order to examine the association between HDT and diagnostic group (probability, *P* of FS diagnosis versus ES), with diagnostic group as the outcome variable (FS = 1) and HDT awareness, BAI, and BDI as predictor variables.

## 3. Results

### 3.1 Participant characteristics

Basic participant demographics are shown in Table 1. There were no significant differences in age (*p* = 0.066) between the three groups. There were significant differences in gender (F (2) = 17.426, *p* < 0.001, h 2 = 0.231) when comparing HC and ES groups (*p* < 0.001) and when comparing ES and FS groups (*p* < 0.001). While both ES and FS groups were predominantly female, there was a greater proportion in the FS group.

**Table 1.**
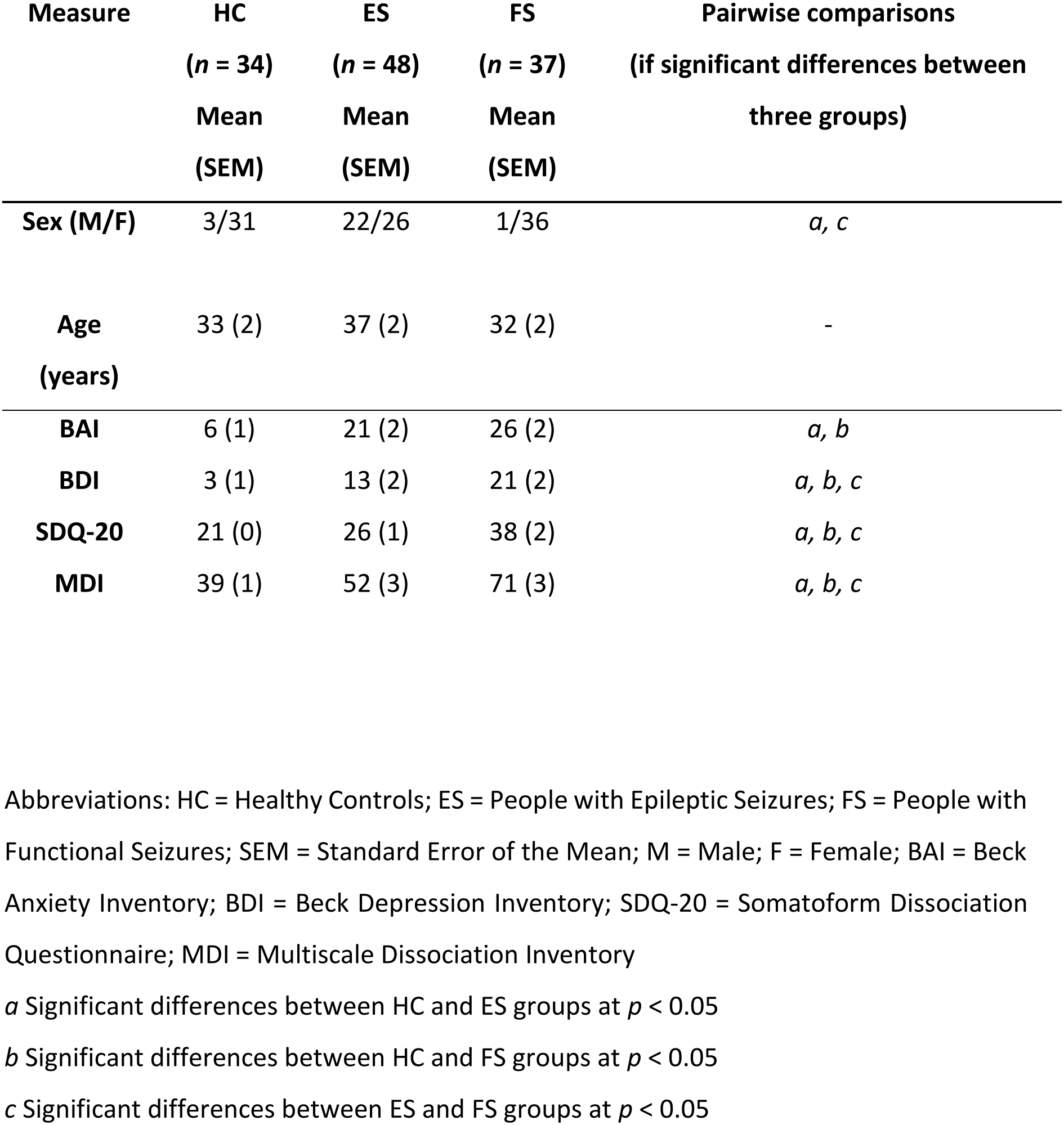
Basic demographic and behavioural measures across the three groups.

### 3.2 Interoceptive assessments

A summary of results pertaining to interoceptive measures is shown in Table 2. All significant P values for the pairwise group comparisons survived multiple comparison testing and remained significant following FDR correction at a threshold of 0.05.

**Table 2.** Measures of interoception across the three groups.

| **Measure** | **HC<br>(*n* = 34)<br>Mean<br>(SEM)** | **ES<br>(*n* = 48)<br>Mean<br>(SEM)** | **FS<br>(*n* = 37)<br>Mean<br>(SEM)** | **Pairwise comparisons (if significant differences between three groups)** |
|---|---|---|---|---|
| **Accuracy_HTT** | 0.71 (0.03) | 0.51 (0.04) | 0.43 (0.07) | *a\*, b\** |
| **Accuracy_HDT** | 56.62 (2.35) | 56.04 (1.88) | 53.38 (2.28) | - |
| **Accuracy_TTT** | 0.75 (0.03) | 0.76 (0.03) | 0.71 (0.04) | - |
| **Sensibility** | 44.23 (1.85) | 53.93 (1.46) | 54.46 (1.55) | *a\*, b\** |
| **Awareness_HTT** | 0.29 (0.09) | 0.23 (0.07) | 0.30 (0.08) | - |
| **Awareness_HDT** | 0.55 (0.03) | 0.60 (0.02) | 0.50 (0.03) | *c\** |

Abbreviations: HC = Healthy Controls; ES = People with Epileptic Seizures; FS = People with Functional Seizures; SEM = Standard Error of the Mean; HTT = Heartbeat Tracking Task; HDT = Heartbeat Discrimination Task; TTT = Time Tracking Task.
*a* Significant differences between HC and ES groups at *p* < 0.05
*b* Significant differences between HC and FS groups at *p* < 0.05
*c* Significant differences between ES and FS groups at *p* < 0.05
\* Significant pairwise comparisons surviving multiple comparison testing and remaining significant following FDR correction for multiple comparisons.

#### 3.2.1 Interoceptive sensibility

Trait interoceptive sensibility (measured through the BPQ) is shown in Figure 1A. Interoceptive sensibility differed significantly across the groups (F (2, 116) = 11.769, *p* < 0.001). Pairwise comparisons demonstrated significant differences when comparing HC and ES groups (*p* < 0.001, FDR-corrected *q* = 0.003) and when comparing HC and FS groups (p < 0.001, FDR-corrected *q* = 0.006), but did not differ significantly between ES and FS groups (*p* = 0.969).

**Figure 1.**
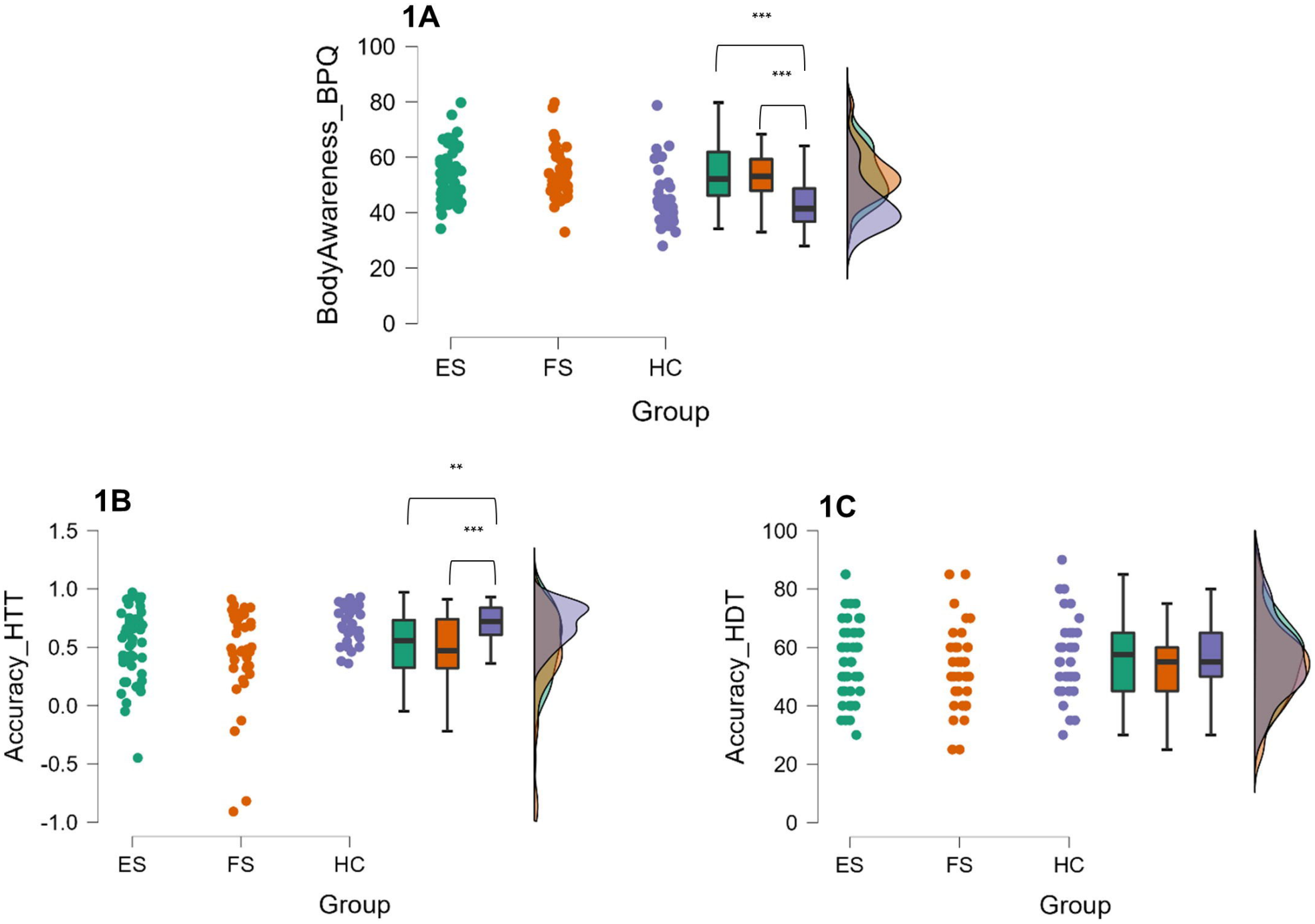
Interoceptive sensibility and interoceptive accuracy in the three groups. Interoceptive sensibility measured through the body awareness section of the BPQ **(1A)** Interoceptive accuracy measured through the HTT **(1B)** and HDT **(1C)** Abbreviations: ES = People with Epileptic Seizures (green); FS = People with Functional Seizures (orange); HC = Healthy Controls (purple); BPQ = Porges Body Perception Questionnaire; HTT = Heartbeat Tracking Task; HDT = Heartbeat Discrimination Task

#### 3.2.2 Interoceptive accuracy

Interoceptive accuracy is shown in Figure 1B and Figure 1C. Statistically significant differences in interoceptive accuracy measured through the HTT were found between the groups (χ^2^ (2) = 12.474, *p* = 0.002) with the highest mean score demonstrated in HC, followed by ES and then FS groups. Pairwise comparisons revealed significant differences in interoceptive accuracy when comparing HC to ES (*p* = 0.010, FDR-corrected *q* = 0.025) and FS (*p* = 0.003, FDR-corrected *q* = 0.014) groups, but not between ES and FS groups (*p* = 0.582). There were no statistically significant differences in interoceptive accuracy measured through the HDT between the three groups (F (2, 116) = 0.609, *p* = 0.546, h 2 = 0.010). Groups did not differ in their performance on the control Time Tracking Task (TTT) (χ^2^ (2) = 1.003, *p* = 0.606).

### 3.3 Behavioural self-report measures

Levels of dissociation (measured through MDI and SDQ), depression (BDI) and anxiety (BAI) differed significantly across the three groups with both clinical groups differing significantly from HC (Table 1). People with FS displayed the highest levels of dissociation, depression, and anxiety, with levels of dissociation and depression being significantly higher than those with ES (*p* < 0.001 and *p* = 0.030 respectively).

### 3.4 Interoceptive awareness

Interoceptive awareness results are shown in Figure 2. There were no significant differences in interoceptive awareness measured through the HTT (HTT awareness – Figure 2A) between the groups (F = 0.293, *p* = 0.747). Significant differences in interoceptive awareness measured through the HDT (HDT awareness – Figure 2B) were found between the groups (F = 5.182, *p* = 0.007). Post hoc analysis revealed statistically significant differences between ES and FS groups (t = 3.214, *p* = 0.005, FDR-corrected *q* = 0.019). No significant differences were found between ES and HC groups (t = 1.531, *p* = 0.280) or between FS and HC groups (t = -1.515, *p* = 0.288).

**Figure 2.**
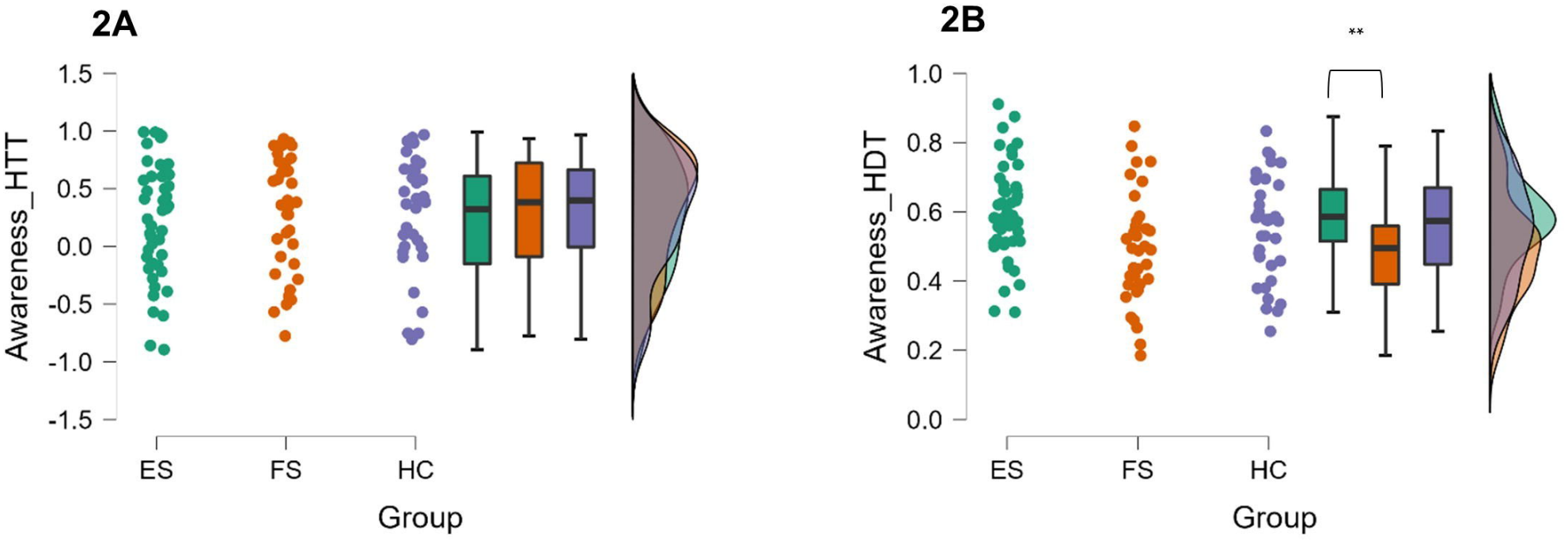
Interoceptive awareness in the three groups. Interoceptive awareness measured through the HTT **(2A)** Interoceptive awareness measured through the HDT **(2B)** Abbreviations: ES = People with Epileptic Seizures (green); FS = People with Functional Seizures (orange); HC = Healthy Controls (purple); HTT = Heartbeat Tracking Task; HDT = Heartbeat Discrimination Task

### 3.5 Other analyses

Given the differences in HDT awareness between ES and FS groups, we conducted a simple correlation analysis to ensure differences in HDT awareness were not attributable to depression or anxiety. No correlation was found between HDT awareness and depression measured through BDI (Rho = -0.147, *p* = 0.111) or between HDT awareness and anxiety measured through BAI (Rho = -0.107, *p* = 0.245).

Logistic regression was performed to ascertain the effects of HDT awareness, anxiety, and depression on the likelihood that a patient would have a diagnosis of FS. Diagnostic group was used as the outcome variable (FS, ES) and HDT awareness, BDI and BAI as covariates. The results of this logistic regression model are shown in Figure 3. The model was statistically significant: (X^2^ (81) = 15.990, *p* = 0.001), suggesting a significant relationship between the outcome (diagnostic group of FS) and the predictor variables. Only HDT awareness was a significant predictor variable for diagnosis (OR = 0.009, *p* = 0.009, Figure 3A) whereas BDI and BAI were not found to be significant predictor variables (Figure 3B and 3C respectively. BDI: OR = 1.041 and *p* = 0.115; BAI: OR = 1.005 and *p* = 0.857). An increase in HDT awareness was associated with a reduced likelihood of a diagnosis of FS, whereas decreasing HDT awareness was associated with an increase in the likelihood of a diagnosis of FS. This model had a sensitivity of 0.568 and specificity of 0.771.

**Figure 3.**
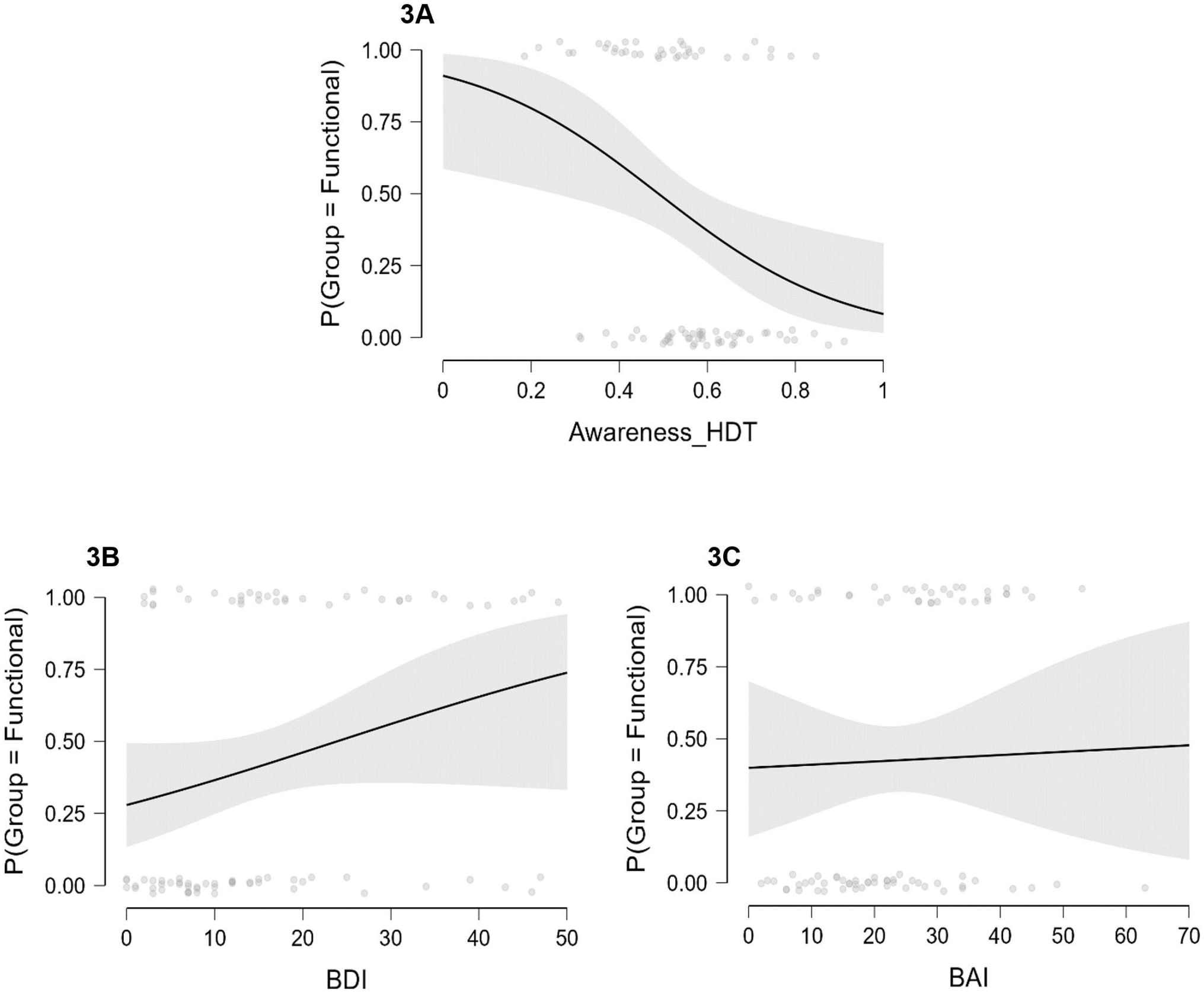
Logistic regression model to examine the effect of interoceptive awareness in predicting diagnostic group (probability, *P* of Functional diagnosis) The outcome variable used was diagnostic group, and predictor variables were interoceptive awareness measured through the HDT **(3A)**; depression measured through the BDI **(3B),** and anxiety measured through the BAI **(3C)** Abbreviations: HDT = Heartbeat Discrimination Task; BDI = Beck Depression Inventory; BAI = Beck Anxiety Inventory

### 3.6 Subgroup analyses

Subgroup analyses were performed for the following: female participants only (excluding male participants), epilepsy subgroups (focal versus generalised), and by temporal lobe versus extra-temporal lobe epilepsy. The results of the subgroups analyses are detailed in the Supporting Information. There were no statistically significant differences in behavioural or interoceptive measures resulting from these subgroup analyses.

## 4. Discussion

The present study examined multiple dimensions of interoception in people with ES and FS and healthy controls. Both clinical groups demonstrated increased self-reported interoceptive sensibility and reduced interoceptive accuracy on the HTT compared with HC, with no significant differences between ES and FS groups on these measures. However, despite the absence of significant group differences in interoceptive accuracy on the HDT, people with FS demonstrated significantly lower metacognitive interoceptive awareness on this task than those with ES, an association that persisted after accounting for anxiety and depression. These findings suggest that, whilst people with ES and FS share certain interoceptive characteristics, they differ in the extent to which they can evaluate the reliability of their own interoceptive perceptions. Whilst a recent study demonstrated reduced heartbeat counting performance in people with epilepsy,^20^ our study extends these observations by examining interoception within a multidimensional framework and identifying metacognitive interoceptive awareness as a dimension that distinguishes the two clinical groups. The distinction between bodily perception and its metacognitive appraisal may have important implications for understanding seizure perception and reporting in epilepsy, and the potential vulnerability of people with epilepsy to developing comorbid FS.

### 4.1 Interoception in epilepsy and functional seizures

People with ES and FS demonstrated a similar pattern of alterations across subjective and objective measures of interoception relative to HC. Both clinical groups reported more frequent experiences of bodily sensations, as indexed by the awareness subscale of the Body Perception Questionnaire (BPQ). In people with ES, this finding is consistent with previous observations of a high prevalence of multi-organ somatic symptoms.^3^ Although interoception has been implicated in somatic symptom disorders, findings regarding interoceptive accuracy is mixed. ^28^ ^29, 30, 31^ Importantly, elevated BPQ scores may reflect several processes, including an increased frequency of bodily sensations, greater attention to these sensations, or differences in their subjective appraisal and reporting. In people with epilepsy, medication effects, seizure-related physiological changes and psychological factors may all contribute to the increased experience of bodily sensations. The absence of significant differences in BPQ scores between ES and FS groups is nevertheless noteworthy, suggesting that an increased subjective experience of bodily sensations is not unique to FS.

Despite elevated self-reported interoceptive sensibility, both ES and FS groups exhibited impaired objective interoceptive accuracy on the HTT relative to HC, with no significant difference between the two clinical groups. This is consistent with a recent study demonstrating reduced heartbeat counting performance in people with epilepsy, FS and a dual diagnosis of ES and FS.^20^ One possible explanation for altered interoceptive performance in epilepsy is that brain networks involved in epileptic seizure generation and propagation overlap with those implicated in interoceptive processing, particularly those involving the thalamus, insula and anterior cingulate cortex. ^17, 18^ ^19^ ^32^ ^33^ ^34^ However, performance on the HTT can also be influenced by non-interoceptive processes, including prior knowledge and beliefs regarding heart rate, ^35, 36^ as well as potentially differences in sustained attention, cognitive function and fatigue. Furthermore, the absence of significant group differences in interoceptive accuracy on the HDT cautions against interpreting our findings as evidence of a generalised impairment of interoceptive accuracy.

Taken together, our findings identify similarities in subjective bodily experiences and cardiac interoceptive task performance between people with ES and FS. Although the mechanisms underlying these observations may differ between the two conditions, the findings raise the possibility that certain alterations in bodily perception are shared across these clinical populations. The clinical consequences of such alterations may, however, depend not only on how bodily information is perceived, but also on how individuals evaluate and interpret that information.

### 4.2 Metacognitive appraisal of interoceptive information

A particularly noteworthy finding was that, despite the absence of significant differences between ES and FS groups in interoceptive accuracy on the HDT, the two groups differed in their metacognitive awareness on this task. Specifically, people with ES demonstrated a greater ability than those with FS to distinguish between their correct and incorrect interoceptive judgements on the basis of their subjective confidence. This association persisted after accounting for anxiety and depression. These findings highlight the dissociable nature of interoceptive accuracy and metacognitive interoceptive awareness, ^14, 15^ suggesting that the ability to perceive bodily signals and the ability to evaluate the reliability of those perceptions may differ across clinical populations. Importantly, neither clinical group differed significantly from HC in HDT awareness, indicating that our findings identify a relative difference between ES and FS rather than establishing a metacognitive deficit specific to FS.

Within a predictive processing framework, bodily perceptions arise through the integration of prior expectations regarding bodily states with incoming afferent sensory information. ^12^ Predictive processing accounts of FND propose that the relative weighting of prior expectations and sensory information may influence the perception and expression of functional symptoms. ^37^ ^38, 39^ Our findings raise the possibility that individual differences in the metacognitive appraisal of bodily perceptions may also be relevant to these processes. The ability to recognise when a perceptual judgement is unreliable may facilitate the reconsideration of that judgement in the light of additional sensory information. Conversely, reduced metacognitive sensitivity may render individuals more vulnerable to maintaining erroneous interpretations of ambiguous bodily sensations. However, reduced metacognitive sensitivity should be distinguished from metacognitive bias, such as a general tendency towards overconfidence or under confidence.^40^ The lower HDT awareness observed in FS relative to ES cannot differentiate between excessive confidence in erroneous perceptions, or differences in the precision or flexibility of prior beliefs between the two groups.

It is noteworthy that differences in metacognitive interoceptive awareness between ES and FS were confined to the HDT. Unlike the HTT, the HDT requires the integration of interoceptive information with external auditory stimuli, such that participants must evaluate the temporal correspondence between internal and external sensory signals. Differences in metacognitive awareness on this task may therefore relate not only to the appraisal of interoceptive information, but also to the appraisal of perceptions arising from the integration of internal and external sensory information. This distinction may be relevant to FS, although the HDT does not directly measure the regulation of attention between internal and external stimuli. A meta-analysis demonstrated that whilst measures of interoceptive accuracy and confidence ratings correlate between the HTT and HDT, measures of interoceptive awareness do not. ^41^ This may reflect differences in the perceptual and cognitive processes engaged by the two tasks, as well as differences in how metacognitive awareness is quantified. Furthermore, in the absence of an equivalent exteroceptive control task, we cannot establish whether the observed group difference is specific to interoceptive metacognition or reflects more general differences in metacognitive processing.

The potential clinical relevance of metacognitive interoceptive awareness in FS is supported by our previous observation that lower HDT awareness was associated with greater reported FS frequency. ^11^ More recent work in a small mixed cohort of individuals with functional motor symptoms and FS has also highlighted the potential relevance of reduced interoceptive insight in the absence of demonstrable differences in interoceptive accuracy.^16^ Whilst the relationship between metacognitive awareness and functional symptom generation remains to be established, these observations suggest that understanding interoception in seizure disorders may require consideration not only of how bodily information is perceived, but also of how individuals evaluate the reliability of their perceptions. This distinction may be particularly relevant to understanding seizure perception and reporting in epilepsy, and the potential vulnerability of people with epilepsy to developing comorbid FS.

### 4.3 Clinical implications of findings

#### 4.3.1 Implications for seizure perception and reporting in epilepsy

The alterations in interoceptive measures observed in people with epilepsy may have implications for understanding the frequently observed discrepancies between self-reported seizure diaries and objective EEG recordings.^4^ Whilst impaired ictal awareness, postictal amnesia and seizures occurring during sleep are recognised contributors to seizure under-reporting,^42^ the potential contribution of interictal differences in bodily perception remains relatively unexplored. The recognition of an epileptic seizure may depend, in part, on the detection and appropriate interpretation of associated changes in bodily state. Reduced interoceptive accuracy could therefore contribute to the under-recognition of epileptic seizures, particularly those associated with subtle subjective or physiological changes in the context of preserved consciousness.

Conversely, the increased frequency of self-reported bodily sensations observed in people with epilepsy may provide greater opportunities for ambiguous bodily experiences to be erroneously attributed to epileptic activity. Within a predictive processing framework, previous experiences of epileptic seizures and expectations regarding their recurrence may influence the interpretation of incoming bodily signals. ^12^ ^35^ Thus, alterations in bodily perception and attribution may be relevant to both seizure under-reporting and over-reporting. Importantly, our findings also highlight the potential relevance of a further dimension of seizure perception, namely the metacognitive appraisal of seizure-related experiences. Individuals may differ not only in their ability to correctly identify an experience as an epileptic seizure, but also in their ability to recognise when such a judgement is likely to be correct or incorrect. These dimensions of seizure perception may have distinct clinical consequences, particularly when therapeutic decisions are based on patients’ subjective accounts of seizure occurrence. Although the present study did not directly assess seizure reporting accuracy, our findings provide a rationale for investigating the relationship between interoception, metacognition and seizure reporting using prolonged objective seizure monitoring.

#### 4.3.2 Implications for co-morbid functional seizures in epilepsy

The similarities in interoceptive measures between ES and FS groups may also be relevant to understanding the recognised coexistence of these conditions.^5^ Our findings raise the possibility that epilepsy is associated with alterations in bodily perception that may represent one of several vulnerability factors for functional symptom development. Within a predictive processing framework, previous experiences of epileptic seizures may establish expectations regarding the nature and significance of particular bodily sensations, which subsequently influence the interpretation of ambiguous sensory information. ^38, 39^ ^36^ This is also consistent with theoretical accounts of FS that emphasise the role of learned representations of seizure-related experiences and behaviours, termed the ‘seizure scaffold’.^43^ In people with epilepsy, previous experiences of epileptic seizures may provide a particularly salient basis for the formation of such representations.

The observation that ES and FS groups differed in metacognitive interoceptive awareness on the HDT, despite no significant differences in task accuracy, raises the possibility that the clinical consequences of altered bodily perception may depend, in part, on the ability to evaluate the reliability of perceptual inferences. We speculate that, in a subgroup of people with epilepsy, reduced metacognitive sensitivity may limit the ability to recognise and reconsider erroneous interpretations of bodily sensations. In conjunction with other factors implicated in FS, including dissociation, altered attentional regulation and autonomic arousal, ^11, 43^ this may contribute to the inappropriate and involuntary activation of learned seizure representations. Importantly, the erroneous attribution of bodily sensations to epileptic activity and the generation of FS are distinct phenomena, although they may share certain underlying perceptual processes.

Whilst these hypotheses remain speculative, our findings provide a rationale for investigating whether people with epilepsy who develop comorbid FS differ from those with epilepsy alone not simply in their perception of bodily information, but also in the metacognitive appraisal of that information. As individuals with a dual diagnosis were excluded from the present study, direct investigation of interoception and metacognition in this population will be necessary to evaluate this hypothesis.

### 4.4 Limitations

This study has several limitations. Its cross-sectional design and focus on group-level differences preclude causal inferences regarding the mechanisms underlying altered interoceptive measures in ES and FS. Furthermore, seizure reporting accuracy was not directly assessed, and individuals with a dual diagnosis of ES and FS were excluded. Consequently, the proposed implications of our findings for seizure misreporting and the development of comorbid FS remain hypotheses requiring direct investigation. The FS and HC data have also been reported previously,^11^ with the principal contribution of the present study being their comparison with a cohort of people with epilepsy.

Medication use across the clinical groups may have influenced task performance, although individuals taking medications with direct cardiac effects were excluded. Whilst a recent study found no significant differences in interoceptive accuracy between people with well-controlled and drug-resistant epilepsy,^20^ the potential contribution of antiseizure medications to interoceptive task performance remains uncertain. Although the principal finding of a difference in HDT awareness between ES and FS persisted in a female-only subgroup analysis (see supporting Information), the marked sex imbalance between the clinical groups, modest sample size and potential influence of other covariates, including educational attainment and body mass index, should be considered when interpreting our findings.

There are also methodological limitations associated with the interoceptive measures employed. Elevated BPQ scores may reflect an increased frequency of bodily sensations/somatic symptoms or increased bodily attention. Performance on the HTT may be influenced by non-interoceptive factors, including prior knowledge and beliefs regarding heart rate, ^35, 36^ as well as differences in cognitive function, sustained attention and fatigue. The observation that group differences in interoceptive accuracy were confined to the HTT highlights the importance of considering the task-specific nature of our findings. Furthermore, the relatively small number of HDT trials and modest levels of task accuracy may limit the reliability of individual estimates of metacognitive sensitivity. Although no significant group differences in HDT accuracy were observed, the potential influence of first-order task performance on estimates of metacognitive sensitivity cannot be excluded.^40^ In the absence of an equivalent exteroceptive control task, it also remains unclear whether the observed group difference reflects alterations specific to interoceptive metacognition or more general differences in metacognitive processing. Finally, the considerable overlap in HDT awareness between the clinical groups, alongside the absence of independent validation and adjustment for all potential confounders, limits the diagnostic interpretation of our findings.

Future studies employing more comprehensive assessments of interoception and metacognition, including across different bodily modalities, may help establish the specificity and clinical relevance of the observed group differences. Within a predictive processing framework, more direct assessments of interoceptive beliefs, confidence and belief updating may also help elucidate the relationship between bodily perception and its metacognitive appraisal. Studies combining interoceptive assessments with objective measures of epileptic seizure occurrence, and studies including individuals with a dual diagnosis of ES and FS, would provide an opportunity to investigate the clinical implications arising from the present findings.

## 5. Conclusions

People with ES and FS exhibit a similar pattern of alterations in interoceptive measures, characterised by elevated self-reported interoceptive sensibility and reduced heartbeat tracking performance relative to HC. However, despite the absence of significant differences in heartbeat discrimination accuracy, people with FS demonstrated lower metacognitive interoceptive awareness on this task than those with ES. These findings highlight the importance of distinguishing the perception of bodily information from the ability to evaluate the reliability of that perception. We propose that these dimensions of interoception may have distinct clinical implications, both for understanding the perception and reporting of epileptic seizures and for understanding vulnerability to the development of comorbid FS in people with epilepsy. Further investigation of these relationships may help elucidate the contribution of interoceptive and metacognitive processes to the subjective experience and behavioural expression of seizures.

## Data Availability

All data produced in the present work are contained in the manuscript.

## Acknowledgments

This study was supported by Wellcome Trust Institutional Strategic Support Funding awarded to MY. SE is supported by a Clinical Research Training Fellowship funded by the Association of British Neurologists and Patrick Berthoud Charitable Trust.

## Ethical Publication Statement

We confirm that we have read the Journal’s position on issues involved in ethical publication and affirm that this report is consistent with those guidelines.

## Supporting Information

Additional supporting information may be found online in the Supporting Information section.

