## Supporting Information for "Comparing dimensions of interoception in epilepsy and functional non-epileptic seizures"

**Supplementary Methodology**

*Description of Interoceptive testing procedures: Heartbeat-Tracking Task (HTT) and Heartbeat Discrimination Task (HDT)*

During the heartbeat tracking task and heartbeat discrimination task, participants’ heartbeats were monitored using a medical grade pulse oximeter (Nonin Xpod 3012LP) with a ‘soft’ sensor (800 SM-1) to prevent finger-pulse sensation. The pulse oximeter was mounted attached to the participants’ index finger and connected to a study laptop.

Following study explanation and informed consent, participants completed the questionnaires prior to interoceptive testing. All participants then performed the interoceptive tasks. To prevent the temporal timing of tones priming participants towards their own heartbeat/ heart rate, the heartbeat discrimination task was always presented after the heartbeat-tracking task. Immediately prior to starting the tasks, participants were asked to sit quietly and told to focus internally, in order to try to feel their own heart beating.

For the heartbeat-tracking task,^1^ participants were required to count their heartbeats during six randomized time windows of varying duration (25, 30, 35, 40, 45 and 50 seconds). A sound was used to indicate when participants should start and stop counting. At the end of each trial, they were instructed to report the number of heartbeats detected to the experimenter. For the heartbeat tracking task, participants were given the following instructions: “Without manually checking, can you silently count each heartbeat you feel in your body from the time you hear *start* to when you hear *stop*.” This was repeated a total of six times using a variety of randomized trial lengths (25, 30, 35, 40, 45 and 50 seconds).

For the heartbeat discrimination task,^2^ participants were played a series of ten tones on the laptop with a frequency of 440 Hz and duration of 100 ms, which were triggered by the heartbeat (synchronous condition) or frequency of 440 Hz and duration of 100 ms with a delay of 300 ms (asynchronous condition). The 300 ms delay in the asynchronous condition adjusts for the average delay (~ 250 ms) between the R-wave and the arrival of the pressure wave at the finger.^3^ Tones were therefore presented at 250 ms or 550 ms after the R-wave, which correspond to maximum and minimum synchronicity judgements respectively.^4^ For the heartbeat discrimination task, participants were given the following instructions: “You will hear ten tones. Please can you tell me if the tones are in or out of sync with your heartbeat.” This was repeated for a total of twenty times (ten in the synchronous condition and ten in the asynchronous condition). At the end of each trial, participants were asked to report if they believed the tones to be synchronous (in time) or asynchronous (out of time) with their own perceived heartbeats. Participants completed a practice trial before moving to the testing conditions.

On each interoceptive trial, participants completed a visual analogue scale (VAS) to signal confidence in their interoceptive decision. Participants were required to rate how confident they were in their interoceptive decision in the form of distance on a slider scale where the far left of the scale indicated “total guess/ no heartbeat awareness” and the far right of the scale indicated “complete confidence/ full perception of the heartbeat.”

Finally, as a control for the heartbeat-tracking task, participants also completed a time tracking task (TTT). For the time tracking task, participants were given the following instructions: “You will hear a *start* and *stop* signal. Please estimate the number of seconds that have elapsed between these signals.” This was repeated a total of six times using a variety of randomized trial lengths (25, 30, 35, 40, 45 and 50 seconds). The TTT served to act as a control for the HTT to ensure that participants are not simply counting time rather than their heartbeats.

*Data analysis: Interoceptive accuracy and sensibility*

Methods for deriving interoceptive accuracy and sensibility have been described previously^5^ and are provided in the description below.

*Interoceptive accuracy (IA) –* To derive measures for interoceptive accuracy for the heartbeat tracking task, heartbeat tracking scores were calculated on a trial-by-trial basis based upon the ratio of perceived to actual heartbeats, using the formula:

1 – (|nbeats_real_ – nbeats_reported_|)/ ((nbeats_real_ + nbeats_reported_)/2)

*(Garfinkel et al 2015)*^5^

The heartbeat tracking scores from each trial were averaged to form a mean heartbeat tracking score for each participant. This measure calculates interoceptive accuracy independent of the number of heartbeats in the trial by normalising the absolute error in perceived heartbeats as a function of the overall number of heartbeats. In addition, the inclusion of reported values (*n*beatsreported) within the denominator mitigated against overestimating performance accuracy in people showing high variance, particularly when more heartbeats were reported than occurred.^6^ For the heartbeat discrimination task, interoceptive accuracy was assessed as a ratio of correct to incorrect synchronicity judgements.

*Interoceptive sensibility -* To assess interoceptive sensibility, the total score on the awareness section of the Porges Body Perception Questionnaire (BPQ) was calculated for each participant.^5^

*Data analysis: Interoceptive awareness*

Methods for deriving interoceptive awareness have been described previously^5, 7^ and are provided in the description below.

Interoceptive awareness for the Heartbeat Discrimination Task (HDT) – Interoceptive awareness represents the trial-by-trial correspondence between performance accuracy on the HDT (correctly identified synchronous or asynchronous decisions) and self-reported confidence (trial-by-trial VAS rating). To compute the diagnostic significance of confidence for accuracy on a trial-by-trial basis, a receiver operating characteristic (ROC) analysis was performed.^5, 8^ For the ROC analysis, the state variable used was correct identification of whether tones were synchronous or asynchronous with the heartbeat; the test variable used was rated confidence through the VAS rating. The area under the ROC curve (AUC) represented the degree to which confidence is predictive of accuracy, thus providing the measure of interoceptive awareness.^5^

Interoceptive awareness for the Heartbeat Tracking Task (HTT)^5^ – For the HTT, on which responses were continuous and not binary, the within-participant Pearson correlation (*r)* between confidence and accuracy provided an index of interoceptive awareness.

Interpretation of interoceptive awareness - Individuals have high interoceptive awareness when they know they performed well when they actually did perform well, or know they performed badly when they actually performed badly on the task.

**Supplementary Results – Sub-group Analyses**

*Subgroup analysis (I) – Female only analysis*

Given the significant differences in gender between the diagnostic groups as outlined in the results section, we performed a subgroup analysis of only female participants (excluding males) in order to ensure the findings were not due to gender differences between the ES and FS groups. The exact same analysis was repeated but including only female participants (ES = 26 females, FS = 36 females, HC = 31 females), and excluded a total of 26 male participants (ES = 22 males, FS = 1 male, HC = 3 males excluded). The results from the female only analysis did not differ from the main analysis, and statistically significant measures presented remained statistically significant. Those measures that were not statistically significant between the diagnostic groups remained so during the subgroup analysis. The results from the subgroup analysis are displayed in Supplementary Table 3.

*Subgroup analysis (II) - Epilepsy subgroups*

Of the 48 ES participants: there were 39 participants with focal epilepsy, 8 participants with generalised epilepsy and 1 with a mixed epilepsy classification. There were no significant differences in age or behavioural measures (anxiety, depression, dissociation) between those with focal and generalised epilepsy. Similarly, there were no significant differences in interoceptive measures (accuracy, sensibility, awareness) between those with focal and generalised epilepsy. The results from this subgroup analysis (focal versus generalised epilepsy) are shown in Supplementary Table 4.

Of the 39 participants with focal epilepsy: there were 22 participants with temporal lobe epilepsy (TLE) and 17 participants with extra-temporal lobe epilepsy (exTLE). The TLE subgroup had slightly higher levels of anxiety, depression and dissociation compared to the exTLE subgroup, but this was not statistically significantly. The TLE subgroup also had slightly decreased accuracy on the HTT compared to the exTLE subgroup, but again this was not statistically significant. The results from this subgroup analysis (TLE versus exTLE) are shown in Supplementary Table 5.

**Supplementary Table 3 - Subgroup analysis: Female participants only***

| **Measure** | **HC**  **(*n* = 31)**  **Mean (SEM)** | **ES**  **(*n* = 26)**  **Mean (SEM)** | **FS**  **(*n* = 36)**  **Mean (SEM)** | **Pairwise comparisons**  **(if significant differences between three groups)** |
| --- | --- | --- | --- | --- |
| **BAI** | 6 (1) | 24 (3) | 26 (2) | *a, b* |
| **BDI** | 4 (1) | 13 (3) | 21 (2) | *a, b, c* |
| **SDQ-20** | 21 (0) | 27 (2) | 37 (2) | *a, b, c* |
| **MDI** | 38 (1) | 52 (4) | 70 (4) | *a, b, c* |
| **Accuracy_HTT** | 0.71 (0.03) | 0.54 (0.06) | 0.42 (0.07) | *a, b* |
| **Accuracy_HDT** | 56.61 (2.53) | 56.73 (2.63) | 53.75 (2.31) | *-* |
| **Accuracy_TTT** | 0.72 (0.04) | 0.76 (0.04) | 0.71 (0.04) | *-* |
| **Sensibility** | 44.64 (1.96) | 54.99 (2.00) | 54.30 (1.58) | *a, b* |
| **Awareness_HTT** | 0.30 (0.09) | 0.12 (0.10) | 0.29 (0.08) | *-* |
| **Awareness_HDT** | 0.56 (0.03) | 0.62 (0.02) | 0.50 (0.03) | *C* |

Abbreviations: HC = Healthy Controls; ES = People with Epileptic Seizures; FS = People with Functional Seizures; SEM = Standard Error of the Mean; BAI = Beck Anxiety Inventory; BDI = Beck Depression Inventory; SDQ-20 = Somatoform Dissociation Questionnaire; MDI = Multiscale Dissociation Inventory; HTT = Heartbeat Tracking Task; HDT = Heartbeat Discrimination Task; TTT = Time Tracking Task;

*a* Significant differences between HC and ES groups at *p* < 0.05

*b* Significant differences between HC and FS groups at *p* < 0.05

*c* Significant differences between ES and FS groups at *p* < 0.05

**The results from the female only analysis did not differ from the main analysis, and statistically significant measures presented remained statistically significant.*

**Supplementary Table 4 - Subgroup analysis: Focal versus Generalised Epilepsy***

| **Measure** | **Focal Epilepsy**  **(*n* = 39)**  **Mean (SEM)** | **Generalised Epilepsy**  **(*n* = 8)**  **Mean (SEM)** | **Pairwise comparisons**  ***(p-value)*** |
| --- | --- | --- | --- |
| **BAI** | 21 (2) | 17 (4) | *0.40* |
| **BDI** | 12 (2) | 14 (6) | *0.55* |
| **SDQ-20** | 27 (1) | 22 (2) | *0.18* |
| **MDI** | 51 (3) | 56 (9) | *0.59* |
| **Accuracy_HTT** | 0.50 (0.05) | 0.58 (0.10) | *0.51* |
| **Accuracy_HDT**  **Accuracy_TTT**  **Sensibility** | 55.90 (2.14)  0.75 (0.03)  53.40 (1.53) | 56.25 (4.61)  0.76 (0.07)  57.41 (4.54) | *0.94*  *0.90*  *0.31* |
| **Awareness_HTT** | 0.26 (0.08) | 0.07 (0.23) | *0.35* |
| **Awareness_HDT** | 0.58 (0.02) | 0.68 (0.05) | *0.07* |

Abbreviations: SEM = Standard Error of the Mean; BAI = Beck Anxiety Inventory; BDI = Beck Depression Inventory; SDQ-20 = Somatoform Dissociation Questionnaire; MDI = Multiscale Dissociation Inventory; HTT = Heartbeat Tracking Task; HDT = Heartbeat Discrimination Task; TTT = Time Tracking Task

**1 participant with mixed epilepsy classification was excluded from this subgroup analysis*

**Supplementary Table 5 - Subgroup analysis: Temporal Lobe Epilepsy versus Extra-Temporal Lobe Epilepsy**

| **Measure** | **TLE**  **(*n* = 22)**  **Mean (SEM)** | **Extra-TLE**  **(*n* = 17)**  **Mean (SEM)** | **Pairwise comparisons**  ***(p-value)*** |
| --- | --- | --- | --- |
| **BAI** | 22 (3) | 20 (3) | *0.68* |
| **BDI** | 13 (2) | 11 (2) | *0.62* |
| **SDQ-20** | 28 (2) | 25 (2) | *0.51* |
| **MDI** | 55 (5) | 47 (3) | *0.26* |
| **Accuracy_HTT** | 0.43 (0.08) | 0.60 (0.06) | *0.12* |
| **Accuracy_HDT**  **Accuracy_TTT**  **Sensibility** | 54.77 (3.11)  0.71 (0.05)  52.65 (1.87) | 57.35 (2.88)  0.80 (0.03)  54.38 (2.60) | *0.56*  *0.18*  *0.58* |
| **Awareness_HTT** | 0.35 (0.10) | 0.16 (0.12) | *0.23* |
| **Awareness_HDT** | 0.58 (0.03) | 0.59 (0.03) | *0.67* |

Abbreviations: TLE = Temporal Lobe Epilepsy; Extra-TLE = Extra-Temporal Lobe Epilepsy; SEM = Standard Error of the Mean; BAI = Beck Anxiety Inventory; BDI = Beck Depression Inventory; SDQ-20 = Somatoform Dissociation Questionnaire; MDI = Multiscale Dissociation Inventory; HTT = Heartbeat Tracking Task; HDT = Heartbeat Discrimination Task; TTT = Time Tracking Task
